# Clinicogenomic and Fragmentomic Characterization of TP53 Y220C Mutations in a Pan-Cancer Liquid Biopsy Cohort

**DOI:** 10.64898/2026.12.10.26369563

**Authors:** Julieta E. Rodriguez, Juliette Samaniego, Yoann Pradat, Killian Maudet, Nicolas Boudergue, Santiago Ponce, Noémie Pata-Merci, Gérome Jules-Clément, Ludovic Lacroix, Claudio Nicotra, Maud Ngo-Camus, Cristina Smolenschi, Antoine Hollebecque, Sarah Figarol, Christophe Massard, Christophe Marzac, Yohann Loriot, Laura Keller, Antoine Italiano, Jean-Baptiste Micol, Damien Vasseur, Elsa Bernard

**Author notes:** co-first authors (Julieta E. Rodriguez, Juliette Samaniego). co-senior authors (Jean-Baptiste Micol, Damien Vasseur, Elsa Bernard).

## Abstract

*TP53* Y220C is a recurrent hotspot mutation in cancer and clonal hematopoiesis (CH), and is currently being explored as a therapeutic target. However, distinguishing tumor-derived from CH-derived *TP53* Y220C mutations detected in circulating cell-free DNA (cfDNA) remains challenging for clinical interpretation and trial enrollment. We analyzed 7,719 patients with pan-cancer cfDNA sequencing to evaluate the prevalence, clinicopathologic associations, and origin of *TP53* Y220C mutations. Mutation origin was assessed using matched leukocyte or tumor sequencing in a subset of patients. Fragmentomic features of mutant cfDNA fragments were analyzed and validated in an independent cohort. *TP53* Y220C mutations were identified in 108 patients (1.4%), representing 2.7% of *TP53*-mutant cases. Among 35 patients with evaluable mutation origin, 54% of *TP53* Y220C mutations were CH-derived and 46% tumor-derived. CH-derived mutations showed lower variant allele frequencies, frequent co-occurring *TP53* mutations, and enrichment for longer cfDNA fragments (169–181 bp), whereas tumor-derived mutations were associated with shorter fragments (122–137 bp). A representative case illustrated the emergence of a CH-derived *TP53* Y220C mutation during MDM2 inhibitor therapy. *TP53* Y220C mutations detected in cfDNA are frequently CH-derived. Integrating fragmentomic analysis may improve mutation origin assignment and patient selection for targeted therapies.

## Introduction

Liquid biopsy has become an increasingly integral component of clinical oncology, particularly through the profiling of plasma cell free DNA (cfDNA).^1,2^ The detection of circulating tumor DNA (ctDNA) within cfDNA informs diagnosis, guides patient-tailored treatment decisions, and enables dynamic disease monitoring.^3–5^ Peripheral blood cells are the major source of cfDNA.^6^ Consequently, somatic mutations present in hematopoietic cells, a common aging phenomenon known as clonal hematopoiesis (CH),^7^ are frequently found during cfDNA profiling.^8–11^ The distinction between tumor-derived and CH-derived mutations remains a critical challenge in liquid biopsy analysis.^12^

*TP53* is the most frequently mutated gene in human cancer.^13^ *TP53* mutations are also common in CH, particularly in patients who have been treated with chemotherapy or radiotherapy.^14^ This overlap complicates the clinical interpretation of *TP53* cfDNA mutations, particularly when matched tumor tissue or white blood cell sequencing is unavailable.^15^

Recent advances in the analysis of cfDNA sequencing data through fragmentomics offer promising strategies to differentiate tumor-derived mutations from other sources, such as CH.^16–19^ Specifically, cfDNA fragments carrying tumor-derived mutations have been shown to be enriched for shorter size compared to wild-type fragments or fragments carrying CH-derived mutations, reflecting differences in nucleosomal organization and chromatin accessibility between tumor and hematopoietic cells.^20–22^

Given the growing development of targeted therapies for specific *TP53* alterations,^23^ accurately determining their origin is crucial for optimizing treatment decisions and ensuring appropriate clinical trial enrollment. Among *TP53* hotspot mutations, *TP53* Y220C is of particular relevance, as it is the target for an investigational small-molecule reactivator currently in phase I/II trials for patients with *TP53* Y220C-mutated solid tumors.^24,25,26^ At our center, eligibility for such trials requires confirmation of the *TP53* Y220C mutations in tumor tissue to avoid enrolling patients with CH-derived mutations. However, tumor samples are often unavailable for confirmatory testing, potentially leading to the exclusion of patients who may otherwise benefit from targeted therapy. This underscores the need for a cfDNA-based method to determine the origin of *TP53* Y220C mutations and support broader patient selection.

In this study, we analyzed a pan-cancer cohort of 7,719 patients profiled with plasma cfDNA panel-based sequencing. We determined the prevalence, clinical, and molecular associations of *TP53* Y220C mutations in this pan-cancer liquid biopsy cohort, and assessed the relative frequency of tumor-derived versus CH-derived mutations. We further characterized the fragmentomic patterns associated with these mutations to identify relevant features that could aid in mutation origin classification directly from cfDNA.

## Results

### Pan-cancer prevalence of TP53 Y220C mutations detected by cfDNA sequencing

In a pan-cancer cohort of 7,719 patients who underwent cfDNA sequencing between May 10, 2021 and December 31, 2024, a total of 5,857 *TP53* mutations were identified across 4,022 (52%) patients (**Figure 1A-B** and **Supplementary Figure 1**). Among these, 133 mutations affecting the *TP53* Y220 residue were detected in 132 patients. The *TP53* Y220C variant accounted for 81% (108/133) of *TP53* Y220 mutations (**Figure 1C**) and was identified in 108 patients, corresponding to an overall prevalence of 1.4% (108/7,719) in the entire cohort and 2.7% (108/4,022) among *TP53*-mutant patients.

**Figure 1.**
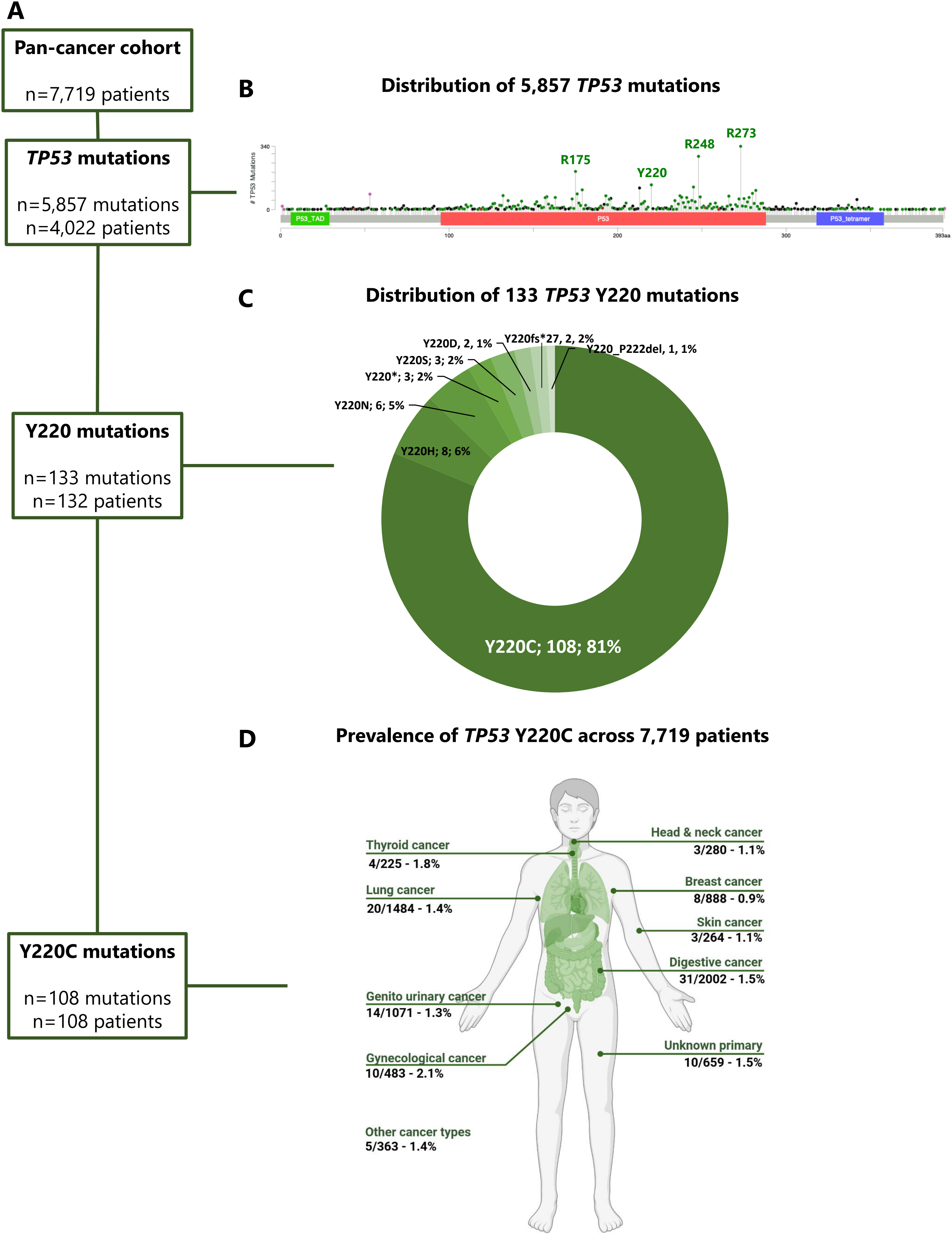
Prevalence of TP53 Y220C mutations in a pan-cancer liquid biopsy cohort. **A.** Number of *TP53*, *TP53* Y220, and *TP53* Y220C mutations identified among 7,719 patients. **B.** Distribution of *TP53* mutations along the gene body. **C.** Relative frequencies of the different mutations affecting the *TP53* Y220 codon. **D.** Prevalence of *TP53* Y220C mutations by tumor type. Created in BioRender. Vasseur, D. (2026) https://BioRender.com/5wea721

Of the patients harboring the *TP53* Y220C mutation, 51% were male, and the median age was 71 years (range, 36–90). The most common primary tumor types were digestive (30%), pulmonary (19%), and genitourinary (13%) (**Table 1** and **Figure 1D**). The median VAF of *TP53* Y220C mutations was 0.7% (range, 0.1–85), similar to that of other common *TP53* hotspot mutations (median 0.6%, 1.0%, and 1.0% for mutations affecting the R273, R248, and R175 residues, respectively) (**Figure 1B** and **Supplementary Figure 2**).

**Table 1.** Patient characteristics. CUP: Cancer of Unknown Primary.

|  |  | n=108 (%) |
|---|---|---|
| Sex | Male | 55 (51) |
|  | Female | 53 (49) |
| Age in years [range] |  | 71 [36–90] |
| Primary Tumor Type | Digestive | 31 (28.7) |
|  | Lung | 20 (18.5) |
|  | Genitourinary | 14 (13.0) |
|  | Gynecologic | 10 (9.3) |
|  | CUP | 10 (9.3) |
|  | Breast | 8 (7.4) |
|  | Thyroid | 4 (3.7) |
|  | Head and Neck | 3 (2.8) |
|  | Skin | 3 (2.8) |
|  | Endocrine | 2 (1.9) |
|  | Non-Hodgkin lymphoma | 1 (0.9) |
|  | Brain | 1 (0.9) |
|  | Thymus | 1 (0.9) |
| Number of previous lines of therapy | 0 | 47 (43.5) |
|  | 1 | 19 (17.6) |
|  | 2 | 14 (13.0) |
|  | ≥3 | 28 (26) |
| Prior Chemotherapy | Platinum salts | 66 (61.1) |
|  | Anthracyclines | 8 (7.4) |
|  | Topoisomerase II inhibitors | 4 (3.7) |
| Prior Radiotherapy |  | 33 (30.5) |

### Determining the origin of TP53 Y220C cfDNA mutations: tumor or clonal hematopoiesis

Given the high prevalence of diverse *TP53* hotspot mutations in both solid cancers, ^13^ CH,^14^ and myeloid neoplasms,^27^ we compared the frequency of *TP53* Y220C mutations in our liquid biopsy pan-cancer cohort to three reference cohorts: 13,030 patients with *TP53*-mutant solid tumors where mutations were detected in tumor tissue,^28^ 493 patients with *TP53*-mutant CH,^29^ and 766 patients with *TP53*-mutant myeloid neoplasms, ^30–33^ where mutations were detected in peripheral blood leukocytes or bone marrow.

In our liquid biopsy pan-cancer cohort, TP53 Y220C mutations were more frequent among TP53-mutant cases than in the tissue-based pan-cancer cohort (2.7% vs. 1.3%; odds ratio 2.1, 95% CI 1.6–2.7, p<0.001), but less frequent than in both the CH cohort (2.7% vs. 4.3%; odds ratio 0.62, 95% CI 0.38–1.05, p=0.06) and the myeloid neoplasm cohort (2.7% vs. 4.3%; odds ratio 0.61, 95% CI 0.41–0.94, p=0.02) (**Table 2**). This intermediate frequency is consistent with a contribution of both tumor-derived and CH-derived mutations to the *TP53* Y220C signal detected in cfDNA.

**Table 2.** Frequency of TP53 Y220C mutation in several cohorts. Mut: mutations; CI: confidence interval. P-values are from the Fisher exact test. Odds ratios over or below 1 denote an enrichment or depletion, respectively, in the pan-cancer liquid biopsy cohorts compared to other datasets. Frequencies and odds ratio were calculated among TP53-mutant cases to allow comparisons independently of overall TP53 mutation rates across cohorts.

|  |  | **Patients with *TP53* mut.** | **Patients with *TP53* Y220C mut.** | **Odds ratio** | **95% CI** | **P value** |
|---|---|---|---|---|---|---|
| Datasets | **Pan-cancer Liquid Biopsy Gustave Roussy** | 4,022 | 2.7% (108) | - | - | - |
|  | **Pan-cancer Tissue Sequencing Cohort** | 13,030 | 1.3% (169) | 2.1 | 1.6-2.7 | <0.0001 |
|  | **Myelodysplastic Neoplasms** | 766 | 4.3% (33) | 0.61 | 0.41-0.94 | 0.02 |
|  | **Clonal Hematopoiesis in Cancer** | 493 | 4.3% (21) | 0.62 | 0.38-1.05 | 0.06 |

Therefore, among the 108 patients with *TP53* Y220C mutations, we assessed the origin of the mutations in 35 (32%) cases using ad hoc digital PCR analysis on paired plasma and peripheral blood leukocytes and/or independent tumor tissue sequencing data (**Supplementary Tables 1-3**, **Supplementary Figure 1** and **Supplementary Figure 3**). Of these 35 cases, the *TP53* Y220C mutation was classified as tumor-derived in 16 (46%) cases and CH-derived in 19 (54%) cases (**Figure 2A**).

**Figure 2.**
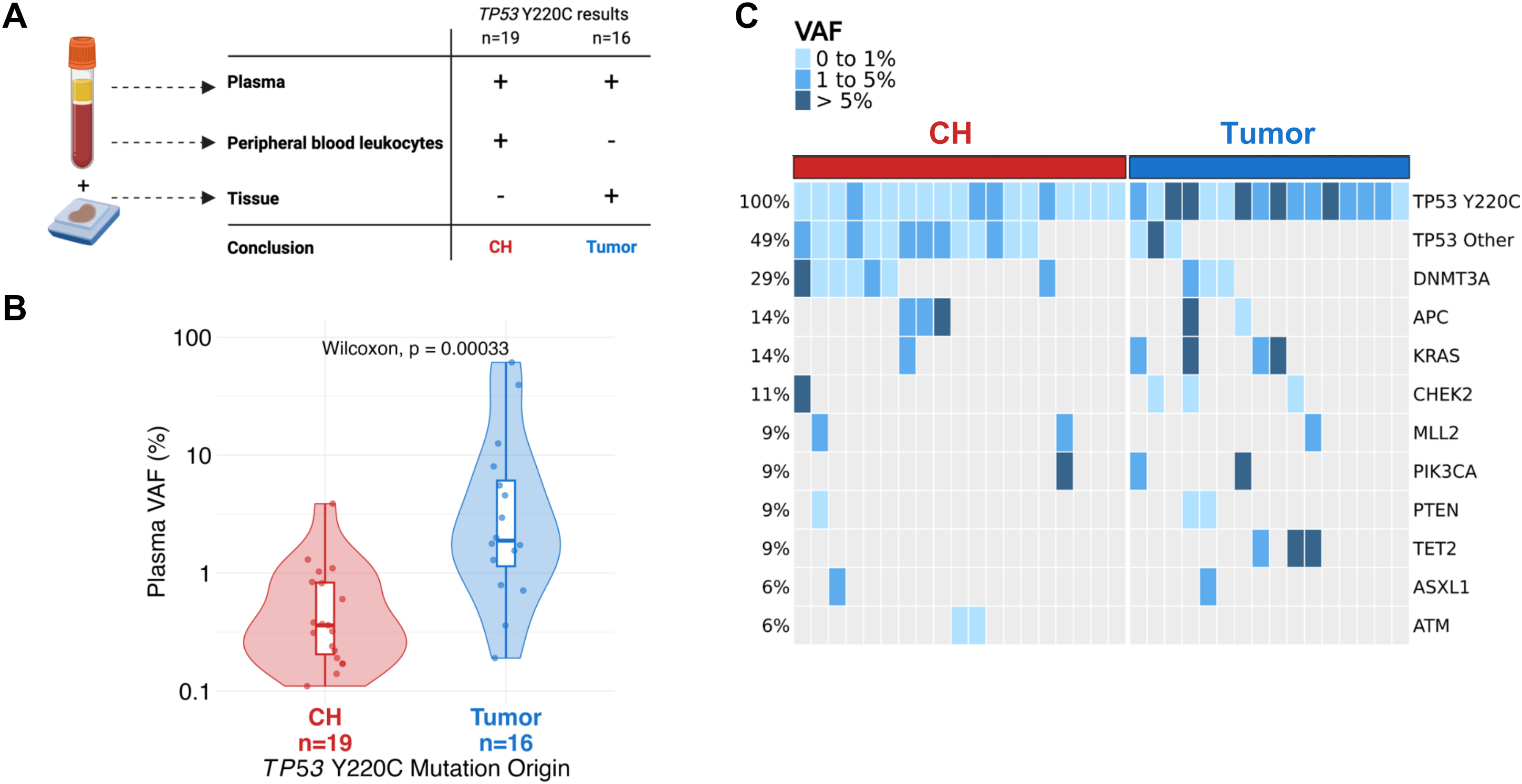
CH-derived versus tumor-derived TP53 Y220C mutations. **A.** Classification of *TP53* Y220C mutations as CH- or tumor-derived in 35 patients, using digital PCR analysis on paired plasma and peripheral blood leukocytes and/or NGS of tumor tissue. **B.** Variant allele frequency (VAF) in cfDNA of CH-derived or tumor-derived *TP53* Y220C mutations. P-value is from the Wilcoxon rank sum test. **C.** Oncoplot depicting the most common co-mutations and their corresponding VAFs in patients with CH-derived or tumor-derived *TP53* Y220C mutations. Genes with at least two mutations in either group (≥6%) are shown. For cases with multiple mutations in the same gene, the maximum VAF is displayed.

We then examined whether molecular or clinical parameters differed between patients with tumor-derived versus CH-derived *TP53* Y220C mutations. The VAF of *TP53* Y220C mutations was higher in tumor-derived compared to CH-derived mutations (median 1.89%, range 0.19-61.3 vs. median 0.36%, range 0.11-3.87, Wilcoxon p<0.001) (**Figure 2B**). Patterns of co-mutations also differed between the two groups (**Figure 2C**). Notably, 14 of 19 CH-derived cases (74%) harbored 34 additional *TP53* mutations (other than Y220C; mean 2.4 per patient), whereas only 3 of 16 tumor-derived cases (19%) harbored 3 additional *TP53* mutations (mean 1.0 per patient) (odds ratio = 11.1, 95% CI 2.0–88.9, p = 0.002). A detailed distribution of *TP53* co-mutations is shown in **Supplementary Figure 4**. *DNMT3A* co-mutations were also more frequent in the CH-derived group (37%) compared to the tumor-derived group (19%), although this difference was not significant (odds ratio=2.5, 95% CI 0.43-18.2, p=0.29). The comparison of clinical features between the tumor-derived and the CH-derived groups is summarized in **Supplementary Table 4**. Patients in the tumor-derived group were predominantly female, with a median age of 62 years, and had typically received fewer prior lines of therapy. This group was clinically heterogeneous, with digestive, breast, and gynecologic cancers comprising the most frequent tumor types. The CH-derived group included more men with a slightly higher median age of 64 years, and demonstrated a greater prior treatment burden. Digestive malignancies were the most common within this group. These differences were not statistically significant and should be interpreted cautiously.

Taken together, these results demonstrate that *TP53* Y220C mutations identified via liquid biopsy are CH-derived in approximately half of cases and are frequently accompanied by additional *TP53* mutations, suggesting an environment that may favor the selection and expansion of multiple *TP53*-mutated hematopoietic clones.

### Fragmentomics supports the identification of the origin of TP53 Y220C directly from cfDNA

Previous studies have shown that cfDNA fragmentomic profiles—such as fragment length distributions—can help distinguish tumor-derived cfDNA from other sources, such as CH-derived cfDNA.^16–19^

Of the 108 patients with *TP53* Y220C mutations, 68 had cfDNA sequencing data available for fragmentomic analysis. First, we analyzed 446,668 cfDNA fragments overlapping with the *TP53* Y220 locus (**Supplementary Figure 5**). The combined size distribution showed prominent peaks at approximately 145bp and 166bp, consistent with mononucleosomal and chromatosomal fragments.^20–22^ Subpeaks with a periodicity of approximately 10bp were also observed between 90 and 140bp, reflecting nucleosomal fragmentation patterns.^20–22^

Next, we compared the size distribution of cfDNA fragments carrying either the wild-type or the mutant *TP53* Y220C allele among the 35 cases previously classified as CH-derived (n=19) or tumor-derived (n=16). The size distributions of the 118,401 wild-type fragments from CH-derived cases and the 83,925 wild-type fragments from tumor-derived cases were largely overlapping, with a common area under the two curves of 0.97 and an area between the curves of 0.07 (**Figure 3A**), consistent with a substantial shared hematopoietic contribution to the wild-type cfDNA fragments in both groups, while not excluding contributions from other normal tissues. Conversely, the size distributions of the 766 mutant fragments from CH-derived cases and the 9,646 mutant fragments from tumor-derived cases showed less overlap, with a common area under the curves of 0.70 and an area between the curves of 0.58 (**Figure 3A**). Differential size enrichment analysis of mutant *TP53* Y220C fragments revealed that the 122-137bp and 283-297bp regions was enriched in tumor-derived mutant fragments, while the 169-181bp region was enriched in CH-derived mutant fragments (**Figure 3B**), consistent with prior findings.^34^

**Figure 3.**
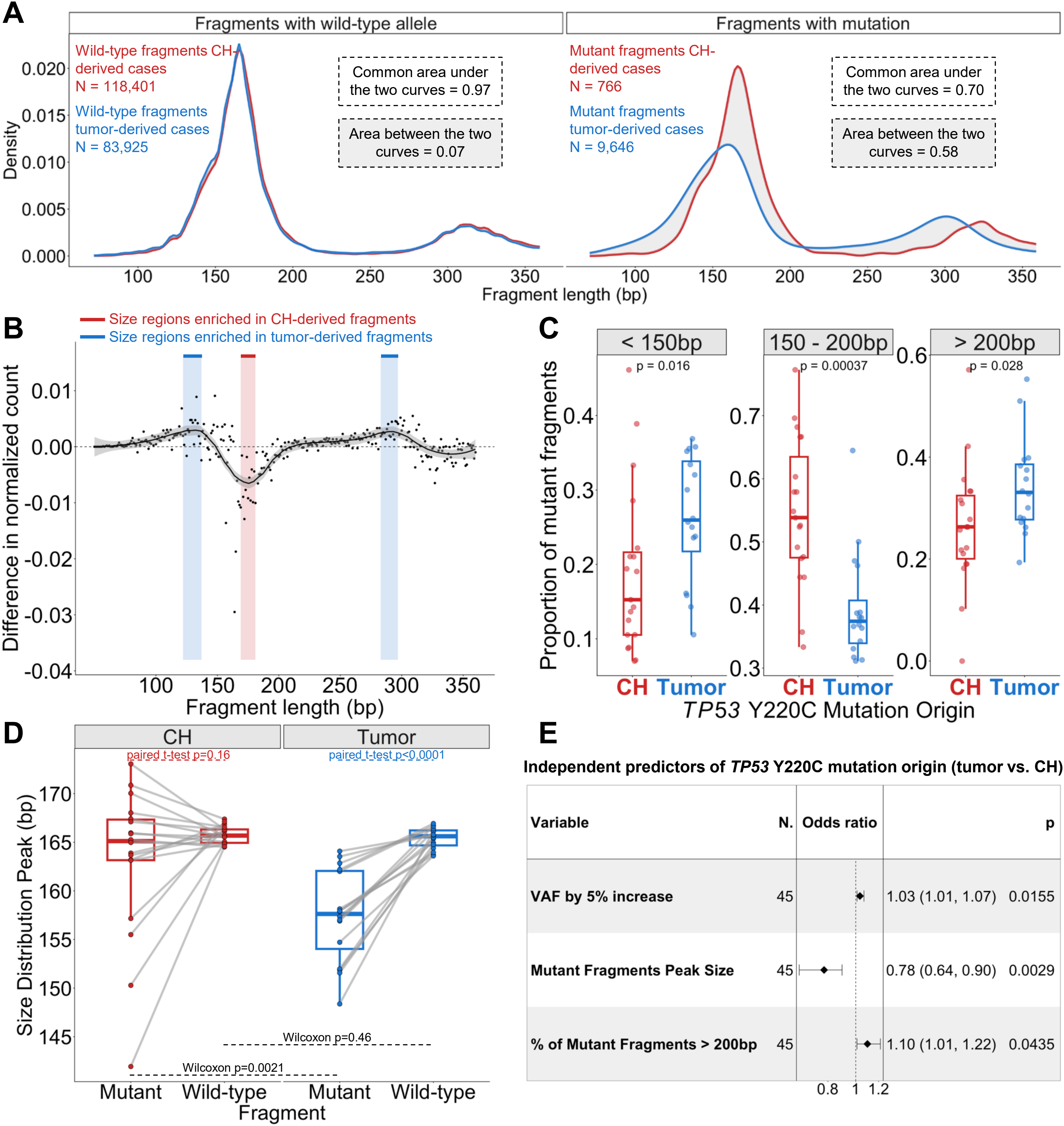
Fragmentomic analysis of TP53 Y220C. **A.** Fragment size density distributions for wild-type fragments (left) and mutant fragments (right) in patients with CH-derived (red) or tumor-derived (blue) mutations. **B.** Differential size enrichment analysis of mutant fragments between CH-derived and tumor-derived cases. The relative enrichment curve was obtained by subtracting the normalized CH profile from the normalized tumor profile. The black line shows a LOESS fit. Highlighted regions correspond to contiguous intervals around each local extremum where the LOESS fit exceeds 90% of the extremum amplitude (≥90% for maxima in tumor-derived cases and ≤90% for minima in CH-derived cases). **C.** Proportion of mutant fragments per patient across three size categories (<150bp, 150-200bp, >200bp), comparing CH-derived and tumor-derived cases. P-values are from the Wilcoxon rank-sum test. **D.** Estimated modal peak fragment sizes for mutant and wild-type fragments in CH-derived and tumor-derived cases. Each dot represents one patient (n=34; 18 CH-derived and 16 tumor-derived) with at least 10 mutant and 10 wild-type fragments. Lines connect mutant and wild-type peak sizes within the same sample. P-values are from paired t-tests (within-sample comparisons) and Wilcoxon rank-sum tests (between groups). **E.** Multivariable logistic regression predicting tumor-derived versus CH-derived status of *TP53* Y220C mutations. The analysis included 45 patients with at least 10 mutant and 10 wild-type fragments from the combined study (n=34) and validation (n=11) cohorts. Odds ratio and 95% confidence intervals are shown.

Last, we performed a patient-level analysis to identify fragmentomic features associated with mutation origin. Patients with tumor-derived *TP53* Y220C mutations had a higher proportion of mutant fragments shorter than 150bp compared to those with CH-derived mutations (median 26% vs. 15%, Wilcoxon p=0.016), as well as a higher proportion of longer fragments (>200bp; median 33% vs. 26%, Wilcoxon p=0.028). Conversely, the proportion of mutant fragments between 150 and 200bp was lower in tumor-derived cases (median 37% vs. 54%, Wilcoxon p=0.00037) (**Figure 3C**). In addition, for each patient with at least 10 mutant and 10 wild-type fragments, we estimated the modal peak of the fragment size distribution separately for mutant and wild-type fragments (**Supplementary Figure 6–7**). Within patients, paired comparisons showed no significant difference between mutant and wild-type peak sizes in CH-derived cases, whereas tumor-derived cases exhibited a marked shift toward lower mutant peak sizes relative to wild-type peak sizes (paired t-test p<0.0001) (**Figure 3D**). Across patients, mutant fragment peak sizes were lower in tumor-derived cases compared to CH-derived cases (median 158 bp vs. 165 bp, Wilcoxon p=0.0021), whereas wild-type fragments showed similar peak sizes between groups (median 166bp in both groups, p=0.46) (**Figure 3D**).

### Validation of fragmentomic findings in an independent cohort

We applied the same fragmentomic analysis to an independent *TP53* Y220C cohort composed of 11 patients with solid tumors with paired cfDNA and leukocyte sequencing (6 CH-derived and 5 tumor-derived cases). Clinical characteristics of the validation cohort are provided in **Supplementary Table 5**. Overall fragment size distributions and differential size enrichment between CH-derived and tumor-derived mutant fragments were consistent across cohorts, supporting the reproducibility of these fragmentomic features (**Supplementary Figure 8**). We then performed an exploratory multivariable analysis to predict the origin of *TP53* Y220C mutations on the combined dataset (study and validation cohorts; n=45, including patients with ≥10 mutant and ≥10 wild-type fragments). The VAF of the mutation, the proportion of mutant fragments >200 bp, and the estimated peak size of mutant fragments were independent predictors of tumor-versus CH-derived mutation status (**Figure 3E**). In an exploratory classification analysis integrating these three variables into a multivariable logistic regression model, leave-one-out cross-validation yielded an area under the receiver operating characteristic curve (AUC) of 0.84, with a sensitivity of 0.86 and specificity of 0.83 at the Youden-optimal threshold (**Supplementary Figure 9**). Given the limited sample size, this model is not clinically validated, and no clinically applicable decision threshold can be defined from the current cohort.

### A case study of CH-derived TP53 Y220C mutation emerging during MDM2 inhibitor therapy

A patient aged 40-45 years with intrahepatic cholangiocarcinoma underwent multiple rounds of systemic therapy and surgical resections. In January 2024, the patient was offered cfDNA plasma sequencing, which identified an *MDM2* amplification as a therapeutic target (**Figure 4** and **Supplementary Table 6**). Additional alterations included *KRAS* amplification, *EGFR* p.F1177fs*11 (VAF 0.12%), and *STK11* p.A347fs*7 (VAF 7.6%). The patient was subsequently enrolled in a phase 1 clinical trial and treated with an *MDM2* inhibitor in combination with an immune checkpoint inhibitor.

**Figure 4.**
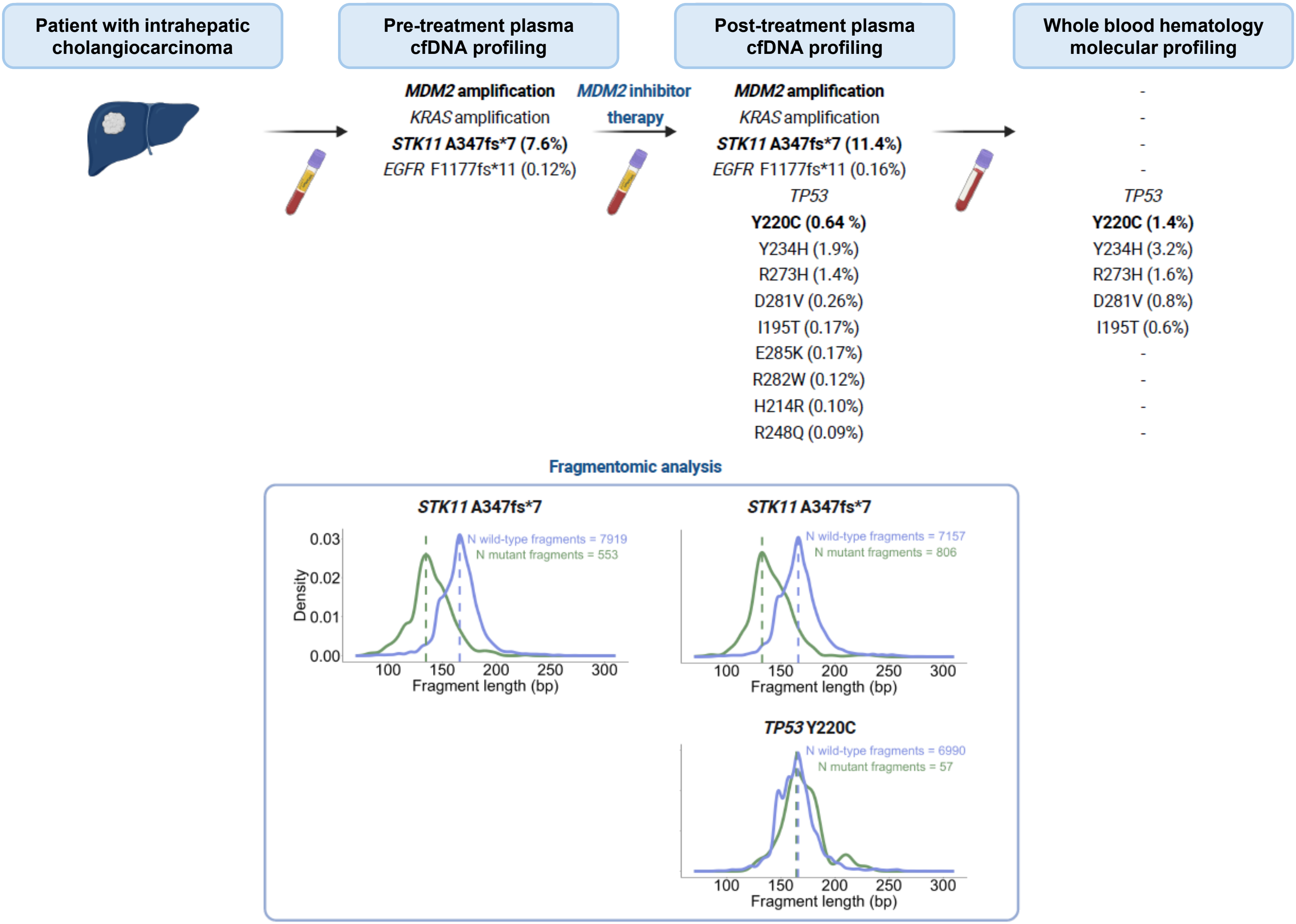
Sequence of molecular analysis at baseline, disease progression, and cytopenia onset in a patient with intrahepatic cholangiocarcinoma. Mutational findings from plasma cfDNA and whole blood sequencing are shown across the three timepoints. Fragmentomic analysis is included for both the dominant tumor-associated mutation (*STK11* A347fs*7) and the *TP53* Y220C mutation. Values in parentheses represent variant allele frequencies. Created in BioRender. Bernard, E. (2026) https://BioRender.com/ihc5y8m

At the time of progression, a post-treatment liquid biopsy was performed in July 2024 to identify potential resistance-associated molecular alterations. Plasma cfDNA analysis revealed the emergence of nine distinct *TP53* mutations, including *TP53* Y220C (VAF 0.64%), none of which had been detected in the pre-treatment molecular assessment (**Figure 4**).

In February 2025, whole blood sequencing analysis was performed by the hematology department to investigate cytopenias, particularly thrombocytopenia (platelet count of 34 G/L) and mild anemia (hemoglobin level of 11 g/dL), which had developed in the patient. Bone marrow aspiration showed normal cellularity and polymorphic features, with no cytological signs of dysplasia, thereby ruling out a myeloid neoplasia post-cytotoxic therapy. Five of the *TP53* mutations previously identified in cfDNA, including *TP53* Y220C (VAF 1.4%), were detected (**Figure 4**). The CHIP molecular tumor board concluded that the findings were consistent with clonal cytopenia of undetermined significance (CCUS),^35^ with an intermediate clonal hematopoiesis risk score (CHRS) score requiring hematological follow-up. The patient did not develop any evidence of hematologic malignancy during the subsequent follow-up. Fragmentomic analysis supported the CH-derived origin of the *TP53* Y220C mutation identified through hematological investigations. The fragment size distribution of the dominant tumor mutation, *STK11* p.A347fs*7, was consistent with a tumor-derived origin at both baseline and post-treatment timepoints, with mutant fragments showing a shift toward shorter lengths compared to wild-type fragments (mutant peak: 135 bp pre-treatment, 133 bp post-treatment; wild-type peak: 166 bp at both timepoints). In contrast, the size distributions of wild-type and mutant *TP53* Y220C fragments were similar, showing no evidence of a tumor-derived fragmentomic pattern (**Figure 4**).

This case highlights the importance of accurately distinguishing tumor-derived from CH–derived *TP53* mutations in cfDNA analysis, particularly during treatment monitoring, to avoid misinterpretation of resistance and guide appropriate clinical decision-making.

## Discussion

Over the past five years, substantial progress has been made in the development of therapies targeting mutant p53, several of which have entered early or late phase clinical trials.^23^ Among the most clinically advanced is APR-246 (eprenetapopt),^36^ a broad-spectrum mutant p53 reactivator that has reached late-phase trials in hematological malignancies and is currently under investigation in combination with pembrolizumab for advanced solid tumors.^23^ Similarly, PC14586 (rezatapopt), ^24^ a first-in-class small molecule that selectively reactivates the *TP53* Y220C mutant, is being evaluated in the phase II PYNNACLE study for patients with *TP53* Y220C-mutated solid tumors.^26^ Arsenic trioxide (ATO), an established treatment for acute promyelocytic leukemia, has shown potential as a mutant p53 reactivator and is being studied in several *TP53*-mutant cancers.^37^ NT-175, a genetically modified autologous T-cell therapy, has also entered into early-stage evaluation in solid tumors with *TP53* R175H mutation.^38^ In parallel to efforts targeting mutant p53, MDM2 inhibitors—such as idasanutlin, siremadlin, and milademetan—continue to be an area of focus for reactivating wild-type p53, despite limitations related to toxicity and resistance, often driven by acquired *TP53* mutations.^23,39^ Newer MDM2 degraders, such as KT-253, may help overcome these challenges.^40^ In our case study, the emergence of a CH-derived *TP53* Y220C mutation under MDM2 inhibitor therapy illustrates how treatment can selectively expand mutated hematopoietic clones. It underscores the difficulty of differentiating tumor-acquired resistance from CH in cfDNA-based monitoring.

While these developments reflect growing interest in *TP53*-targeted strategies, our findings highlight a crucial diagnostic challenge: not all *TP53* Y220C mutations detected in cfDNA originate from tumors. In our cohort, 55% of *TP53* Y220C mutations were classified as CH-derived and only 45% as tumor-derived. CH-derived mutations were associated with lower VAFs and often co-occurred with additional *TP53* alterations, suggesting ongoing selection and expansion of *TP53*-mutated hematopoietic cells in patients with advanced cancer.

Importantly, tumor-derived fragments exhibited distinct fragmentomic features compared to CH-derived counterparts, including enrichment for shorter fragment sizes. Although similar fragmentomic differences have been observed for other mutations,^16–18,34^ this represents, to our knowledge, the first application of this approach to *TP53* Y220C. We further validated these findings in an independent cohort, demonstrating consistent fragmentomic patterns across sequencing platforms and institutions. Although limited in size and therefore insufficient for definitive clinical validation, this analysis reinforces the potential utility of fragmentomics as a complementary tool for origin classification in cfDNA. While we focused on *TP53* Y220C because of its immediate clinical relevance in the ongoing PYNNACLE trial of rezatapopt, the analytical framework developed here is intended to be extensible, and future studies will assess whether similar fragmentomic patterns apply to additional *TP53* hotspot variants.

Despite these advances, our study has several limitations. First, the retrospective design and single-institution setting may limit generalizability. Second, although the screening cohort was large (n = 7,719 patients), mutation origin could be confirmed in only 35 of 108 *TP53* Y220C cases, reflecting both the low prevalence of this variant (1.4% of cfDNA profiles) and the logistical constraints of confirmatory testing. This limited sample size reduces statistical power for fragmentomic classifier optimization and multivariable modeling, and precludes the definition of robust clinical thresholds at this stage. Accordingly, our findings should be considered hypothesis-generating, providing a framework for fragmentomic classification of therapeutically relevant *TP53* mutations. Future research should focus on refining classification approaches and validating these methods in larger, multi-center cohorts to enhance the clinical utility of liquid biopsy in precision oncology.

## Methods

### Study population

The STING trial (NCT04932525) is an ongoing, tumor-agnostic study designed to identify genomic alterations using next-generation sequencing (NGS) with FoundationOne® Liquid CDx assay, which targets 324 cancer-related genes. Within this trial, we identified a subset of patients from a single center (Gustave Roussy) who harbored the *TP53* Y220C mutation (official nomenclature NM_000546.5:c.659A>G and NP_000537.3:p.Tyr220Cys) (**Supplementary Figure 1**). Retrospective clinical data were collected from medical records. The prevalence of *TP53* Y220C mutations was assessed without applying a minimum variant allele frequency (VAF) threshold. An independent validation cohort (Institut Universitaire du Cancer de Toulouse) of patients with solid tumors harboring *TP53* Y220C mutations in plasma was analyzed using paired cfDNA and leukocyte sequencing with a targeted 146-gene panel (MSK-ACCESS, SOPHiA Genetics). The STING trial (NCT04932525, registration date: 2021-06-01) was reviewed and approved by the French Ethics Committee (Comité de Protection des Personnes, CPP) approval number 2020-A03547-32, 2021-02-17; and by the institutional review board (CSET No. 2020/3196). All study procedures were conducted in accordance with the Declaration of Helsinki and applicable regulatory requirements. Written informed consent was obtained from all patients.

### Public datasets

The relative frequency of *TP53* Y220C mutations compared to other *TP53* mutations was assessed using publicly available datasets from cBioPortal (cbioportal.org). These included (i) a pan-cancer cohort of 13,030 patients with *TP53*-mutant solid tumors profiled using paired tumor-normal tissue sequencing,^28^ (ii) a CH cohort comprising 493 *TP53*-mutant individuals,^29^ and (iii) a combined cohort of 766 patients with *TP53*-mutant myeloid neoplasms, profiled using peripheral blood or bone marrow sequencing.^30–33^

### Samples processing

Blood samples were collected in EDTA tubes (BD Vacutainer, Becton Dickinson and Company, Cat. No. 368861) and divided into two aliquots for whole blood and plasma analyses. Plasma was separated by centrifuging the whole blood at 1,000 × g for 10 minutes, within 4 hours of the collection. The resulting supernatant (plasma) was then subjected to a second centrifugation at 14,000 × g for 10 minutes at room temperature to remove residual cellular debris. Cell-free DNA (cfDNA) was extracted from the plasma using the Maxwell® RSC cfDNA Plasma Kit (Promega, Cat. No. AS1840), following the manufacturer’s instructions. Genomic DNA was isolated from whole blood using the Maxwell® RSC Blood DNA Kit (Promega, Cat. No. AS1400), also according to the manufacturer’s protocol.

### Classification of mutation origin

*TP53* Y220C mutations were classified as tumor-derived or CH-derived based on digital PCR analysis performed on paired plasma and peripheral blood leukocytes and/or matched tumor tissue sequencing data. The following primers and probes (reference sequence NM_000546.6) were used: forward primer (TTGCGTGTGGAGTATTTGGA), reverse primer (CTTAACCCCTCCTCCCAGAG), mutant probe (TGGTGCCCTGTGAGCCGC), and wild-type probe (TGGTGCCCTATGAGCCGC). Digital droplet PCR (ddPCR) analysis was performed using the Naica system (Stilla Technologies®, Villejuif, France), with each sample analyzed in duplicate. When applicable, droplet counts were pooled across replicate chambers to increase the number of analyzed droplets and improve analytical sensitivity. The limit of blank (LOB) was determined for each primer/probe combination using a pool of wild-type plasma samples and the manufacturer’s statistical tool <u>stillatechnologies.com/digital-pcr/statistical-tools/limit-detection/</u> (**Supplementary Table 1**). The LOB corresponded to 0 droplets for plasma and 5 droplets for peripheral blood samples in single-replicate measurements. The limit of detection (LOD) was defined as the minimal number of target copies required to achieve a 95% probability of detection above background, based on Poisson modeling. In plasma, the LOD was 3 copies per reaction (∼0.5 copies/µL), whereas in peripheral blood samples the LOD was 11 copies (∼1.0 copies/µL). Pooling replicate chambers improved sensitivity by lowering the concentration-based LOD. Variant allele fraction (VAF) was calculated as the ratio of mutant to total copies. Samples were classified according to LOB and LOD thresholds: results at or below the LOB were considered negative; results above the LOB but below the LOD were considered detectable but not reliably quantifiable; and results at or above the LOD were considered positive. When tumor tissue sequencing data were available, *TP53* Y220C mutations were classified as tumor-derived if detected in tumor tissue and as CH-derived if absent from tumor tissue. In the absence of tumor tissue, mutation origin was inferred from paired plasma and peripheral blood ddPCR results, integrating both detection thresholds and the relative distribution of mutant signal between compartments. Mutations were classified as tumor-derived when detected in plasma above the LOB, with absent or minimal signal in peripheral blood (i.e., at or below the LOB). Conversely, mutations were classified as CH-derived when detected in peripheral blood above the LOB, particularly when the signal was comparable to or higher than that observed in plasma. Confirmatory analyses were performed using nanoplate-based digital PCR (QIAcuity One, Qiagen) with identical primers and probes.

### Fragmentomic analysis

Fragment sizes were calculated from the sequencing aligned reads (BAM files) using the *fRagmentomics* R package.^41^ Read pairs in which at least one read overlapped the position of the mutation of interest were selected using *samtools*. The mapped start position of both reads and their corresponding CIGAR string were then used to calculate fragment lengths, accounting for soft-clipped bases, insertions, and deletions. Each fragment was assigned a mutational status based on the presence or absence of the mutation on one or both reads in the pair. Fragment size distributions were inferred by Gaussian kernel density estimation using the density() function in R with default parameters for bandwidth selection. The modal peak fragment size was defined as the fragment length corresponding to the maximum of the kernel density estimate. Differential size enrichment curves were generated by subtracting normalized density profiles between groups.

### Statistical analysis

Categorical variables were compared using Fisher’s exact test. Continuous variables were compared using the Wilcoxon rank-sum test (across-sample comparisons) or paired t-test (within-sample comparisons). Multivariable logistic regression was performed to explore predictors of mutation origin (tumor-derived vs. CH-derived), including pre-specified variables based on biological relevance and univariable analyses. Given the limited sample size, no data-driven variable selection or formal model performance assessment was performed. No adjustment for multiple comparisons was applied, as analyses were exploratory; p-values are therefore reported descriptively. All analyses were performed in R version 4.4.1.

## Ethics

Patients from Gustave Roussy were enrolled in the STING precision medicine study (NCT04932525). The STING master protocol received a favorable opinion from the Comité de protection des personnes Sud-Méditerranée, France, at its meeting on 2 February 2021 (registration no. 2020-A03547-32, CNRIPH reference 21.01.11.59952). The TP53 Y220C ancillary study (EA104) was approved by the STING principal investigator through the study’s internal review process. Study procedures were conducted in accordance with the Declaration of Helsinki and applicable regulatory requirements. All patients in the STING cohort provided written informed consent for participation in the genomic analyses.

## Acknowledgements

This work was supported by Prism—National Precision Medicine Center in Oncology funded by the France 2030 program and the French National Research Agency (ANR) [grant number ANR-23-IAHU-0002]. Y.P. was supported by the ARC Foundation Fellowship program. E.B. was supported by the Edward P. Evans Foundation, the INSERM ATIP-Avenir Program, the Gustave Roussy Foundation, and the Qube Research & Technologies Foundation.

## Author Contributions

D.V., E.B., J.R. conceptualization; E.B., D.V. and J-B.M. supervision; J.R. and E.B. wrote the main manuscript text; D.V. and J.R. project administration; D.V. and J.S. prepared figures; J.S. formal analysis, data curation; Y.P. and K.M. software; S.F. and L.K contributed patients and clinical annotation data to the validation cohort; N.B., S.P. N.P, G.J., L.L., C.N., M.N., C.S., A.H., C.M., C.Mar., Y.L., A.I review & editing. All authors have read and approved the manuscript.

## Data Availability

Due to patient privacy and institutional regulations, the datasets generated and analyzed during the current study are not publicly available. De-identified data may be made available from the corresponding author upon reasonable request and subject to approval by the relevant institutional authorities.

