## Supplementary Figures for "Clinicogenomic and Fragmentomic Characterization of TP53 Y220C Mutations in a Pan-Cancer Liquid Biopsy Cohort"

### Supplementary Figure 1. Study flowchart.

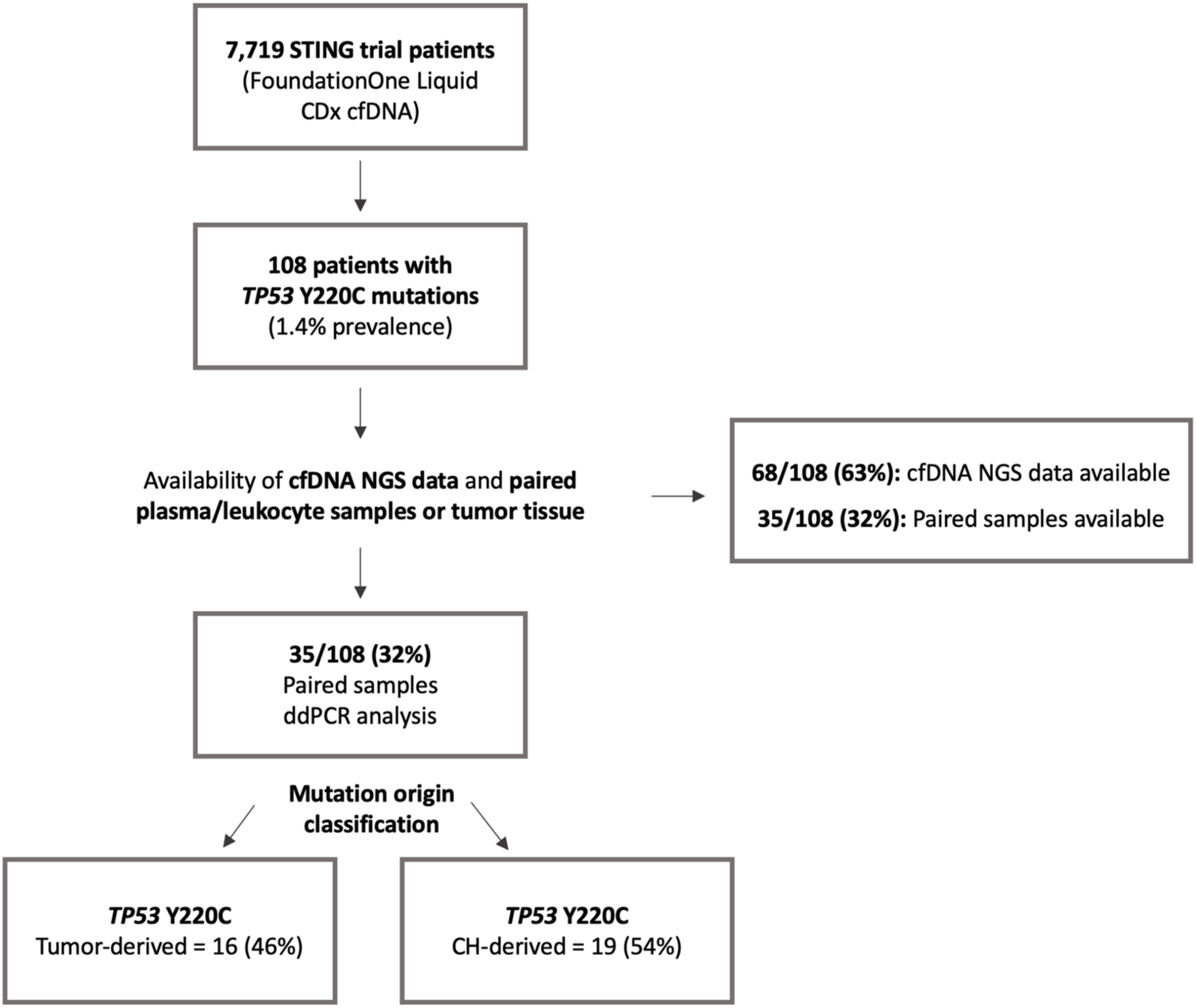

**Supplementary Figure 2**. **Comparative evaluation of variant allele frequency between cases with *TP53* Y220C or other *TP53* mutations.** Comparison of variant allele frequency (VAF) of *TP53* Y220C versus other *TP53* mutations, including the most common hotspot mutations. VAF data were not available for 71 of the other *TP53* mutations. P-value is from the Kruskal-Wallis test.

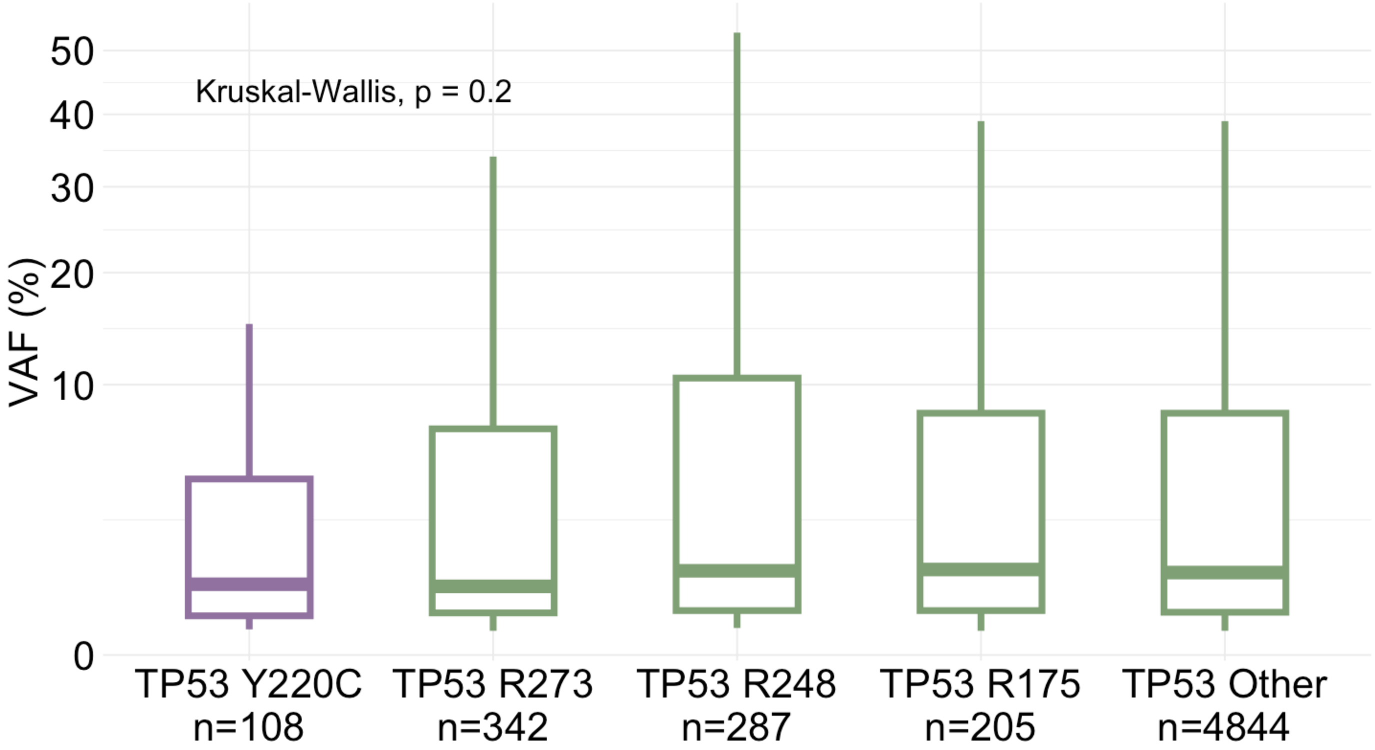

**Supplementary Figure 3**. **Determination of the origin of *TP53* Y220C mutations in 35 patients using a combination of genotyping techniques.** In 13 cases, paired plasma and peripheral blood leukocytes were analyzed by ddPCR and tumor tissue by NGS. In 14 cases, paired plasma and peripheral blood leukocytes were analyzed by ddPCR but tumor tissue was not available. In 8 cases, paired plasma and tumor tissue were analyzed by NGS.

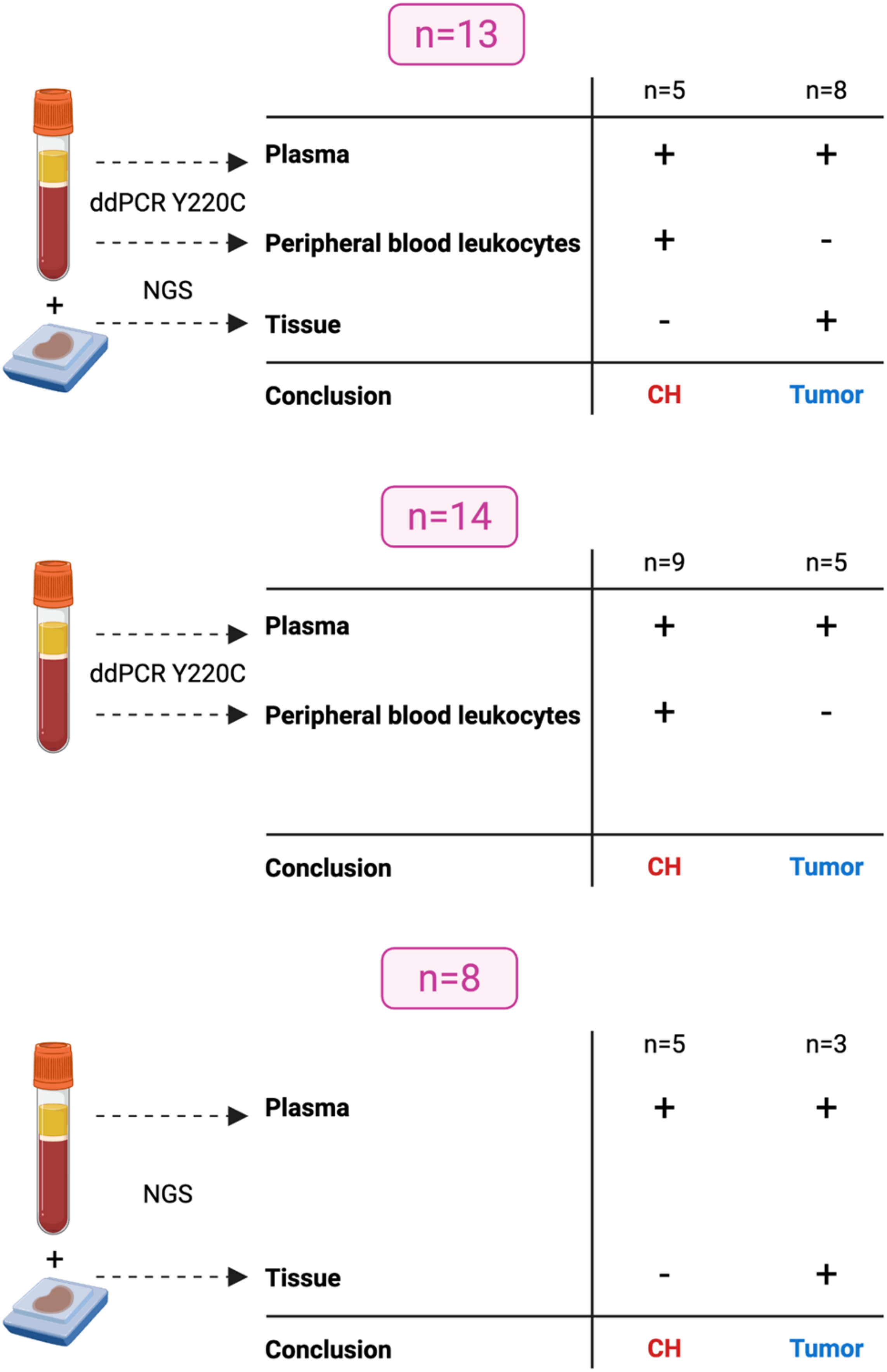



| | n=5 | n=8 |
|---|---|---|
| **Plasma** | + | + |
| **Peripheral blood leukocytes** | + | - |
| **Tissue** | - | + |
| **Conclusion** | **CH** | **Tumor** |



| | n=9 | n=5 |
|---|---|---|
| **Plasma** | + | + |
| **Peripheral blood leukocytes** | + | - |
| **Conclusion** | **CH** | **Tumor** |



| | n=5 | n=3 |
|---|---|---|
| **Plasma** | + | + |
| **Tissue** | - | + |
| **Conclusion** | **CH** | **Tumor** |

**Supplementary Figure 4**. ***TP53* co-mutations oncoplot.** Oncoplot of *TP53* co-mutations in patients with CH-derived and tumor-derived *TP53* Y220C mutations. In CH-derived cases, 14 of 19 patients (74%) harbored a total of 34 additional TP53 mutations (other than Y220C), whereas in tumor-derived cases, 3 of 16 patients (19%) harbored 3 additional mutations. Colors indicate variant allele frequency (VAF).

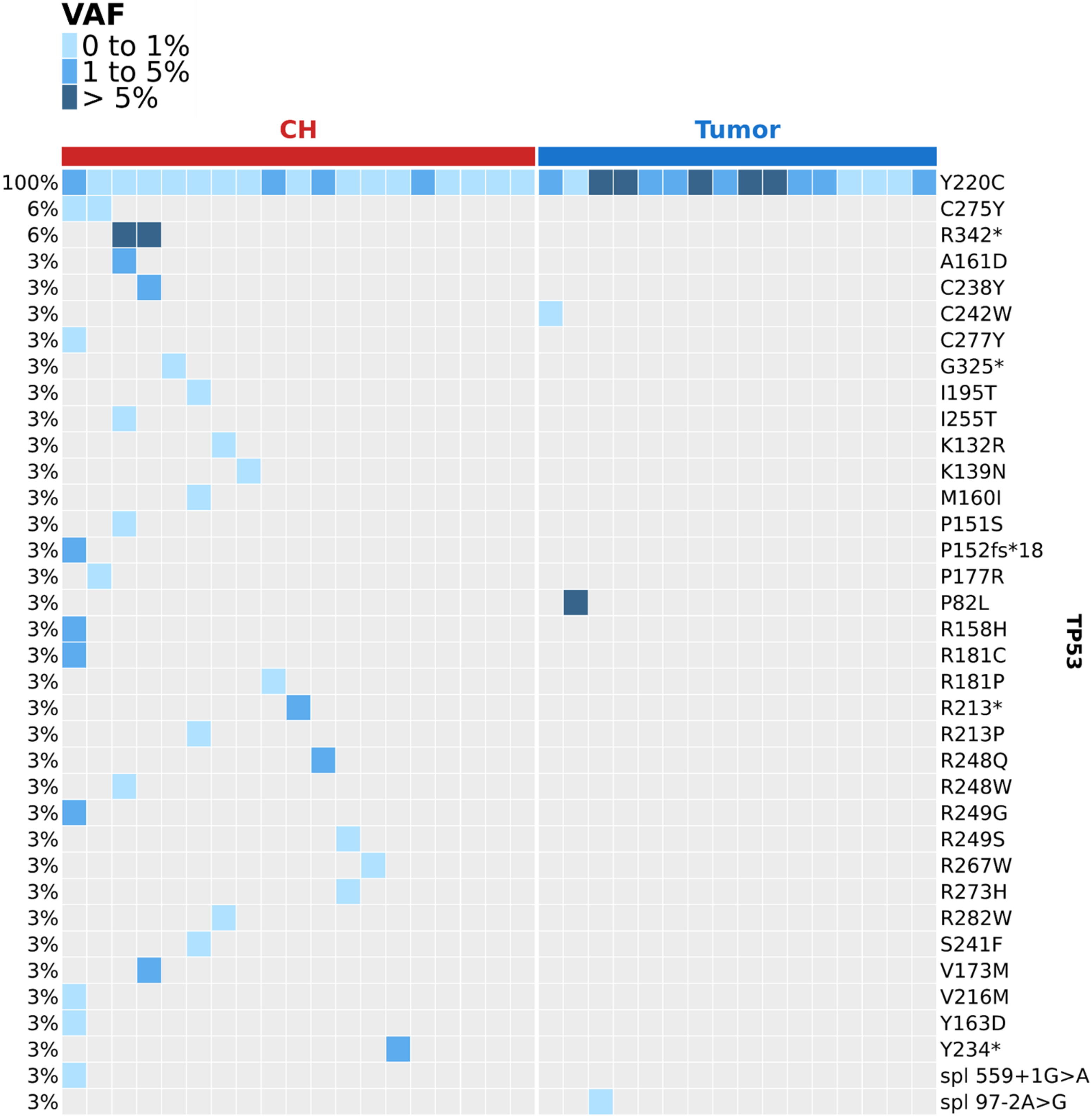

**Supplementary Figure 5**. **Fragment size profile of 446,668 cfDNA fragments** from 68 patients with *TP53* Y220C mutations overlapping the position of the mutation. **Top**: density estimation of fragment sizes between 90 and 350bp. Dotted vertical lines indicate 147, 157 and 165bp. **Bottom**: zoomed-in view of the density between 90 and 140bp. Dotted vertical lines indicate 112, 122, 132, and 140bp.

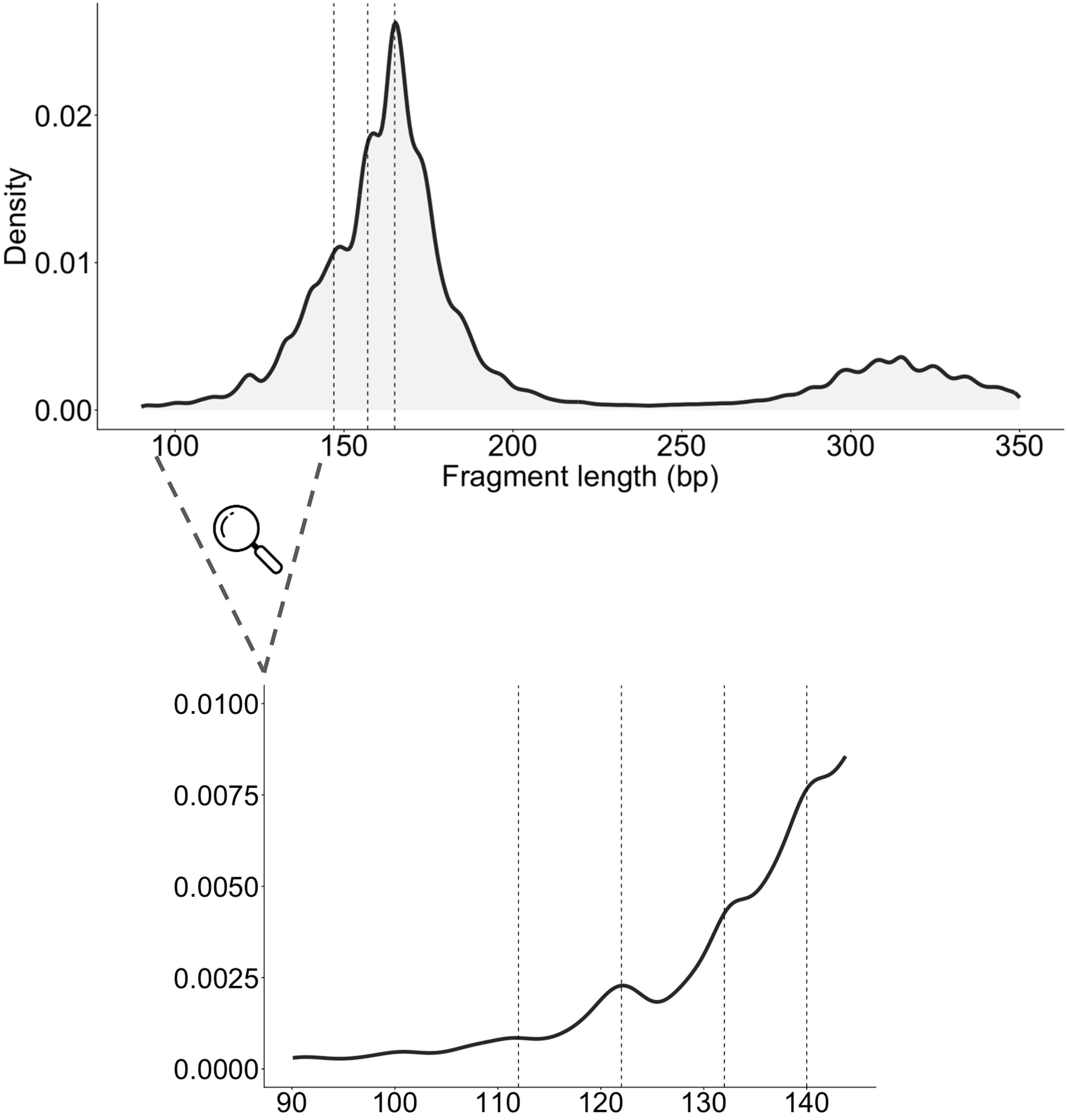

**Supplementary Figure 6. Size distribution of mutant and wild-type fragments for each patient with tumor-derived *TP53* Y220C mutations** and with at least 10 mutant and 10 wild-type fragments (n=16 patients). Mutant and wild-type fragments are shown in **green** and **purple**, respectively. Estimated peak sizes for both distributions are indicated with dotted vertical lines. The total number of mutant (N mut) and wild-type (N wt) fragments is annotated on each facet.

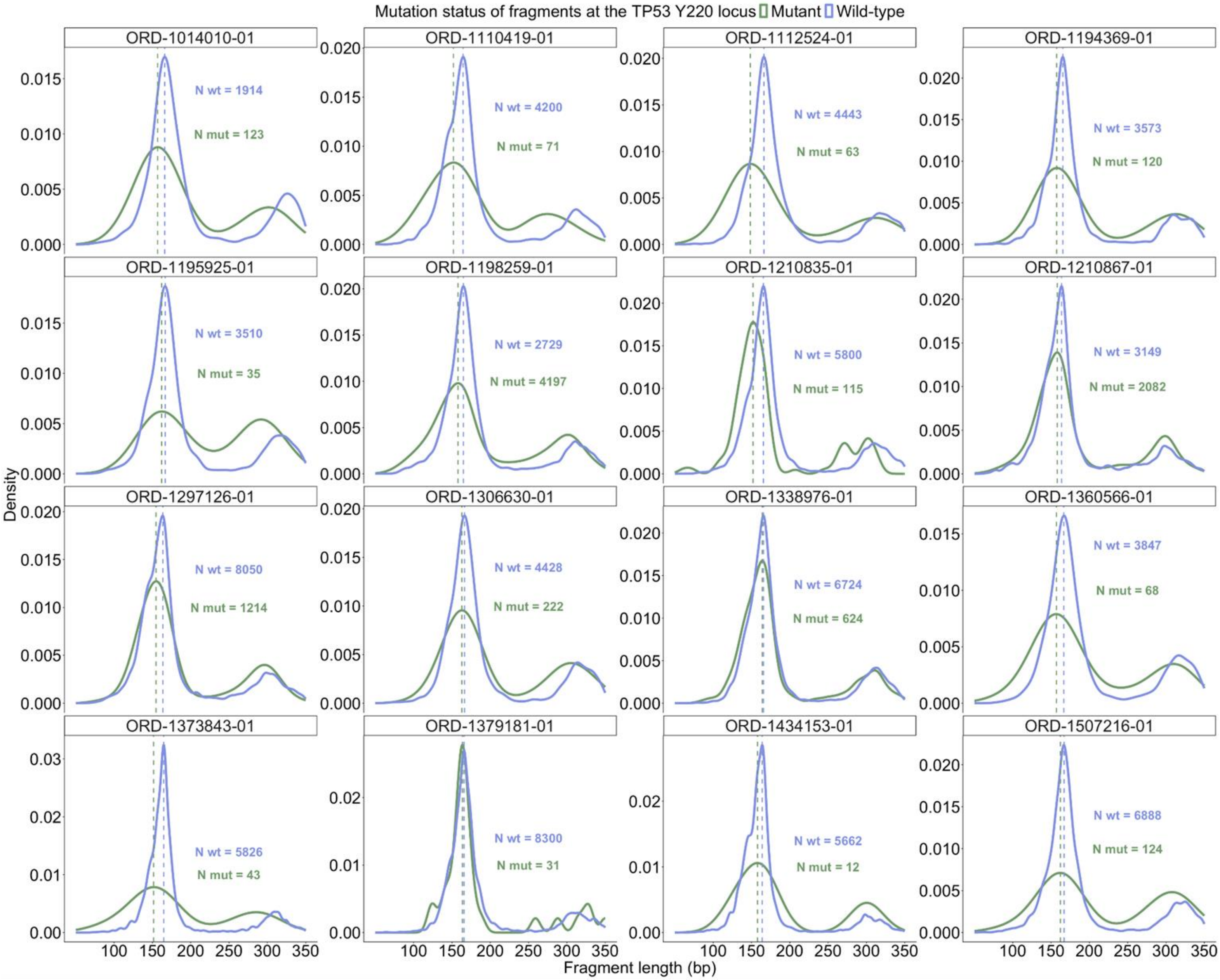

**Supplementary Figure 7**. **Size distribution of mutant and wild-type fragments for each patient with CH-derived *TP53* Y220C mutations** and with at least 10 mutant and 10 wild-type fragments (n=18 patients). Mutant and wild-type fragments are shown in **green** and **purple**, respectively. Estimated peak sizes for both distributions are indicated with dotted vertical lines. The total number of mutant (N mut) and wild-type (N wt) fragments is annotated on each facet.

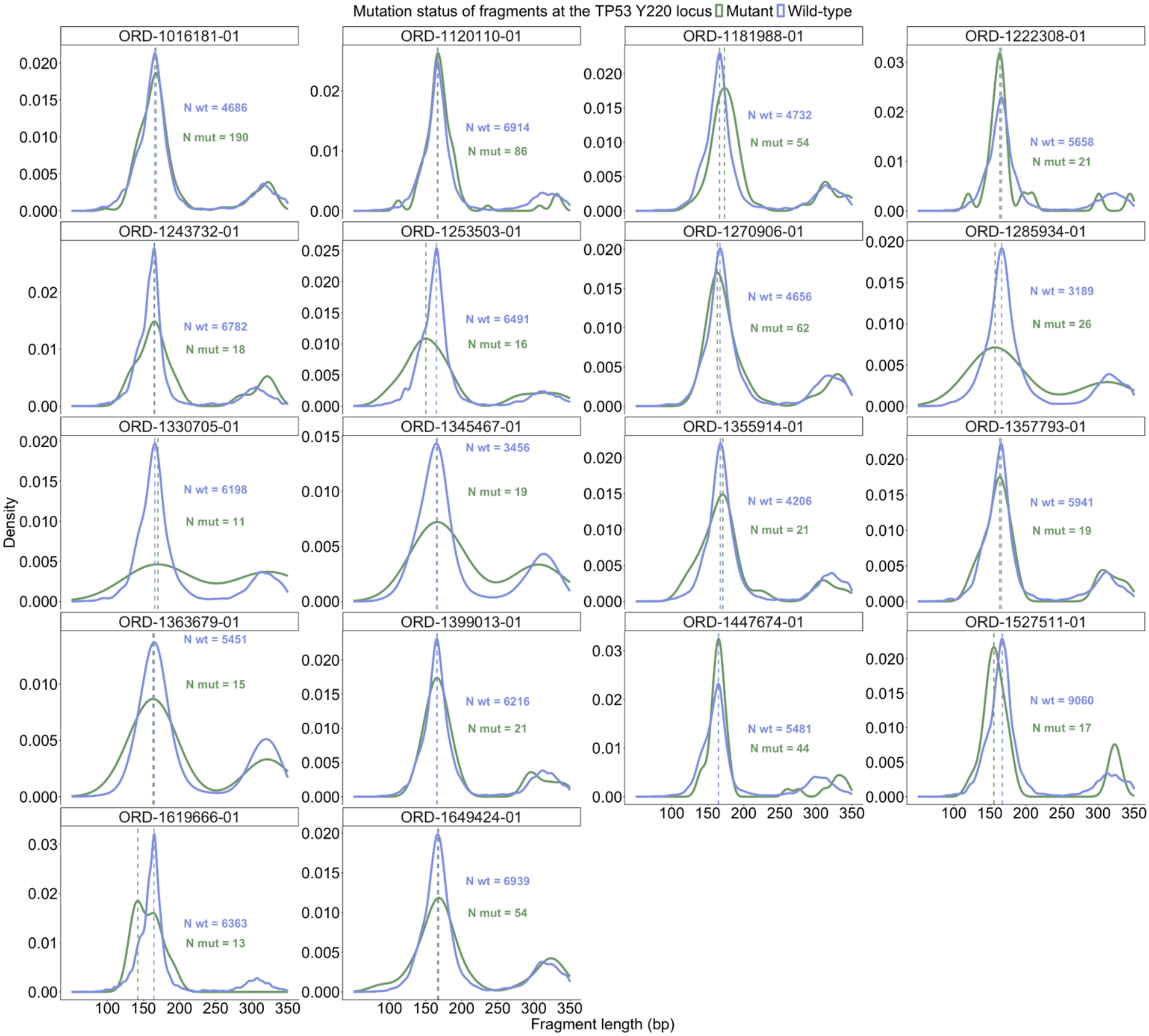

**Supplementary Figure 8**. **Fragmentomic analysis of the validation cohort. A.** Fragment size density distribution for wild-type fragments (left) and mutant fragments (right), from patients with CH-derived (red) or tumor-derived (blue) mutations. Dotted vertical lines indicate 145 and 165 bp. **B.** Differential size enrichment analysis of mutant fragments between CH-derived and tumor-derived cases. The enrichment curve was obtained by subtracting the normalized CH profile from the normalized tumor profile. The black line shows a LOESS fit. **C.** Estimated modal peak fragment sizes for mutant and wild-type fragments in CH-derived and tumor-derived cases. Each dot represents one patient (≥10 mutant and ≥10 wild-type fragments). Lines connect mutant and wild-type peak sizes within the same sample. P-values are from paired t-tests (within-sample comparisons) and Wilcoxon rank-sum tests (between groups). **D.** Comparison of mutant fragment size density between the study (GR; yellow) and validation (IUCT; grey) cohorts in patients with CH-derived (left) or tumor-derived (right) mutations. Dotted vertical lines indicate 145 and 165 bp. GR: Gustave Roussy; IUCT: Institut Universitaire du Cancer de Toulouse.

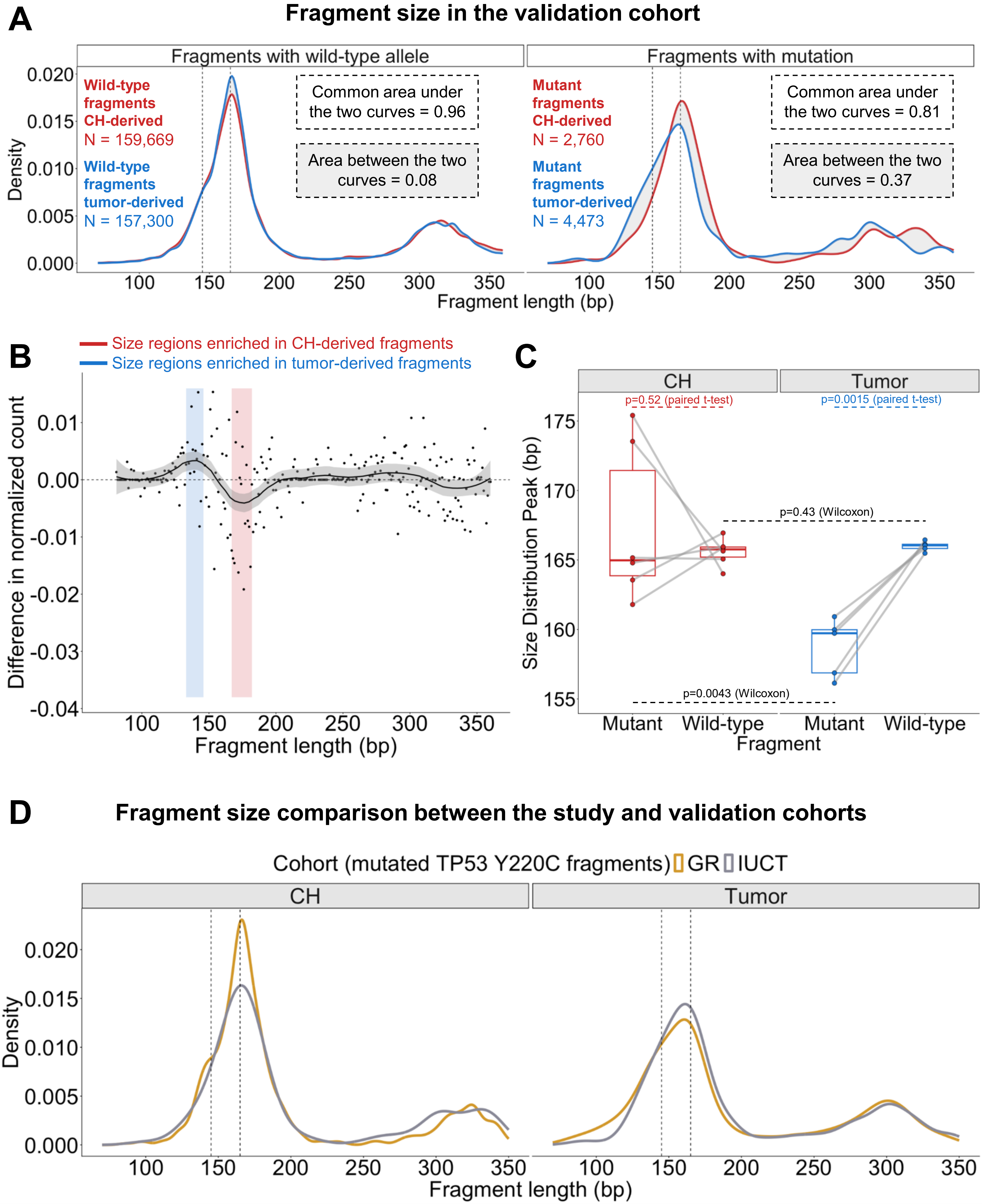

A
Fragment size in the validation cohort
Fragments with wild-type allele
Fragments with mutation
Density
0.020
0.015
0.010
0.005
0.000
Wild-type fragments CH-derived
N = 159,669
Wild-type fragments tumor-derived
N = 157,300
Common area under the two curves = 0.96
Area between the two curves = 0.08
Mutant fragments CH-derived
N = 2,760
Mutant fragments tumor-derived
N = 4,473
Common area under the two curves = 0.81
Area between the two curves = 0.37
100 150 200 250 300 350
100 150 200 250 300 350
Fragment length (bp)
B
Size regions enriched in CH-derived fragments
Size regions enriched in tumor-derived fragments
Difference in normalized count
0.01
0.00
-0.01
-0.02
-0.03
-0.04
100 150 200 250 300 350
Fragment length (bp)
C
CH
Tumor
p=0.52 (paired t-test)
p=0.0015 (paired t-test)
p=0.43 (Wilcoxon)
p=0.0043 (Wilcoxon)
Size Distribution Peak (bp)
175
170
165
160
155
Mutant Wild-type
Mutant Wild-type
Fragment
D
Fragment size comparison between the study and validation cohorts
Cohort (mutated TP53 Y220C fragments) GR IUCT
CH
Tumor
Density
0.020
0.015
0.010
0.005
0.000
100 150 200 250 300 350
100 150 200 250 300 350
Fragment length (bp)

**Supplementary Figure 9**. **Exploratory classification analysis.** Receiver operating characteristic (ROC) curve for a multivariable logistic regression model integrating VAF, the proportion of mutant fragments >200 bp, and the estimated mutant fragment peak size to distinguish tumor-derived from CH-derived *TP53* Y220C mutations. Model performance was evaluated using leave-one-out cross-validation in the combined study (n=34) and validation (n=11) cohorts (total n=45). The area under the ROC curve (AUC) was 0.84, with a sensitivity of 0.86 and specificity of 0.83 at the Youden-optimal threshold.

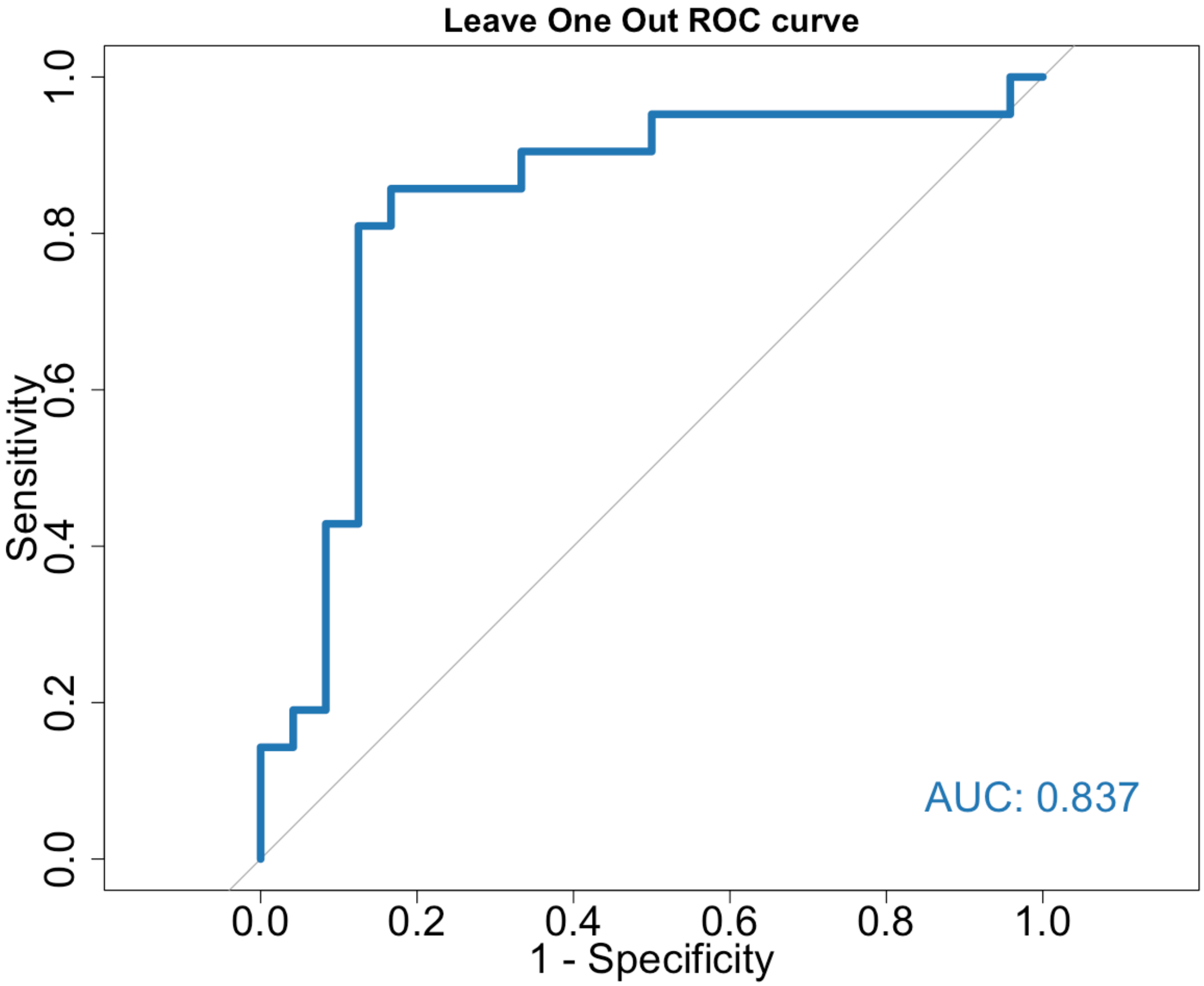

### List of Supplementary Tables

**Supplementary Table 1*.* Digital droplet PCR limit of blank.**

**Supplementary Table *2.* Classification of 35 patients with *TP53* Y220C mutations as tumor-derived or CH-derived.**

**Supplementary Table *3.* Baseline characteristics between patients with vs. without mutation origin confirmation**

*Other: 2 melanomas; 1 skin squamous carcinoma; 1 glioblastoma, 1 sarcoma

**Supplementary Table *4.* Clinical characteristics of tumor-derived vs. CH-derived groups.**

CH (clonal hematopoiesis), CUP (cancer of unknown primary).

**Supplementary Table *5.* Clinical characteristics of the validation cohort.**

**Supplementary Table *6.* Sequence of molecular analysis in a 45-year-old patient with intrahepatic cholangiocarcinoma treated with MDM2 inhibitor.**
